# Vital Agent: an auditable, locally hosted system for signal-quality review of wearable ECG and PPG, with a bounded large language model

**DOI:** 10.64898/2026.11.30.26369256

**Authors:** Van-Khoa D. Le, Nguyen Doan Trung Truc, Nguyen Viet Ha, Huynh Thai Duong, Ho Tuan, Phan Manh Ha, Thao Nguyen Hieu, Vo Tan Hoang, Hong Phuc Vo, Vinh Chau, Louise Thwaites, Hai Bich Ho

**Affiliations:** Oxford University Clinical Research Unit, Ho Chi Minh City, Vietnam; School of Science, Engineering & Technology, RMIT University, Ho Chi Minh City, Vietnam

**Keywords:** wearable sensing, signal quality, research software, provenance, electrocardiography, photoplethysmography, large language models

## Abstract

Selecting wearable recordings for analysis requires traceable decisions on how much signal is usable, where and why. We describe Vital Agent, a locally hosted program for signal-quality review of electrocardiographic (ECG) and photoplethysmographic (PPG) recordings, and evaluate it as deployed.

Deterministic software decides each 30-second window from signal-quality indices and stores the decision with the measured value and threshold of every failed check, the rules and the software version. A reviewer’s revision becomes a new version beside the original; approval is audited and a report cites the approved version. A local large language model (LLM) routes requests and explains stored evidence but computes no index and writes no label. We re-checked every stored field after an optimisation, traced one public recording from upload to approved export with the LLM switched off, compared the readability model and the LLM with visual labels on 600 segments from 36 unused participants, scored the LLM against answers computed from 208 held-out recordings, and ran scripted conversations through the deployed chat.

After optimisation, all 72 191 stored windows matched field by field. In the traced recording, a window rejected because a beat-to-beat gap of 3.186 s exceeded 3.0 s was accepted by the reviewer, the machine decision was kept, and the approved report cited version 2 without the model. In 30 days the service completed 184 assessments without a failure. On the visual labels, the readability model reached a balanced accuracy of 0.856 and the LLM 0.668. The LLM reported stored measurements reliably but answered questions spanning many windows correctly in only 45.0% when reading the results table. In conversation it answered 51% to 84% of keyed questions on three fresh sets; change actions were disabled and none ran, but earlier builds sometimes claimed an edit had been saved until a code guard prevented it.

Storing each decision with its measured reason, keeping the original beside every revision and exporting only approved versions made the program reproducible and auditable, and let the LLM be evaluated as a component whose errors cannot alter the record. Statements about actions need deterministic checks.

## 1. Introduction

A wearable recording may contain hours of signal good enough for heart rate yet few uninterrupted intervals in which every beat can be located, and for heart-rate variability that difference decides whether a recording can be used. Established signal-quality indices draw on agreement between beat detectors, spectra and beat morphology, and open-source libraries make many of them available [1, 2, 3, 4, 5, 6]. They compute the indices, but leave the reviewer to record which rules were applied, why each window was excluded, who changed a decision and which version entered the dataset. Interactive platforms go further: PhysioZoo, for example, lets a user correct detected beats and mark low-quality ECG segments before computing heart-rate variability [7]. Following one task through both makes our aim concrete. A reviewer who rejects a segment there records an annotation; in Vital Agent the software’s original verdict is stored with the measured value and threshold that triggered it, the reviewer’s change becomes a new version beside it, and an exported report cites the approved version. The contribution is this record around each decision, which another investigator can audit and replay.

Large language models (LLMs) offer a way to examine such findings in ordinary language. Unlike questions about medical knowledge, a question about one recording, such as its longest usable interval, has an answer that the stored measurements fix, so the model’s statements can be checked against them [8, 9, 10].

We describe and evaluate Vital Agent, a locally hosted system for reviewing the signal quality of wearable ECG and PPG. Deterministic software makes and stores every decision with its evidence; a reviewer may revise a decision without losing the original; and a local LLM explains the stored evidence but cannot change it. We asked whether the decisions are reproducible and traceable, how the system performed at the study site, and how faithfully the LLM conveys the evidence, including across many windows, as a judge of readability and in conversation. Supplementary material S2 gives the full methods and results; the protocol (S1) records when each analysis was added.

## 2. Methods

### 2.1. System design

Deterministic code owns every number and label, and evidence is committed to the database before any text is generated (Fig. 1). The software reads CSV, Parquet, EDF and WFDB recordings and processes consecutive 30-second windows on the original time axis. Each window is tested against physiological limits on heart rate, agreement between two beat detectors, beat morphology, beat-to-beat intervals, flat, saturated or missing samples and, for ECG, band-power ratio; a device-specific logistic model flags five-second segments in which not every beat can be located. A window is accepted only if it passes every check and fewer than two of its six segments are flagged. A recording is acceptable when at least 75% of windows pass, marginal from 40% to less than 75%, and poor below 40%. Each failed check is stored with its value and threshold, and the rule set, library and software versions are stored with every job as a decision manifest (Fig. 2). The readability model is evaluated in a companion study.

**Figure 1.**
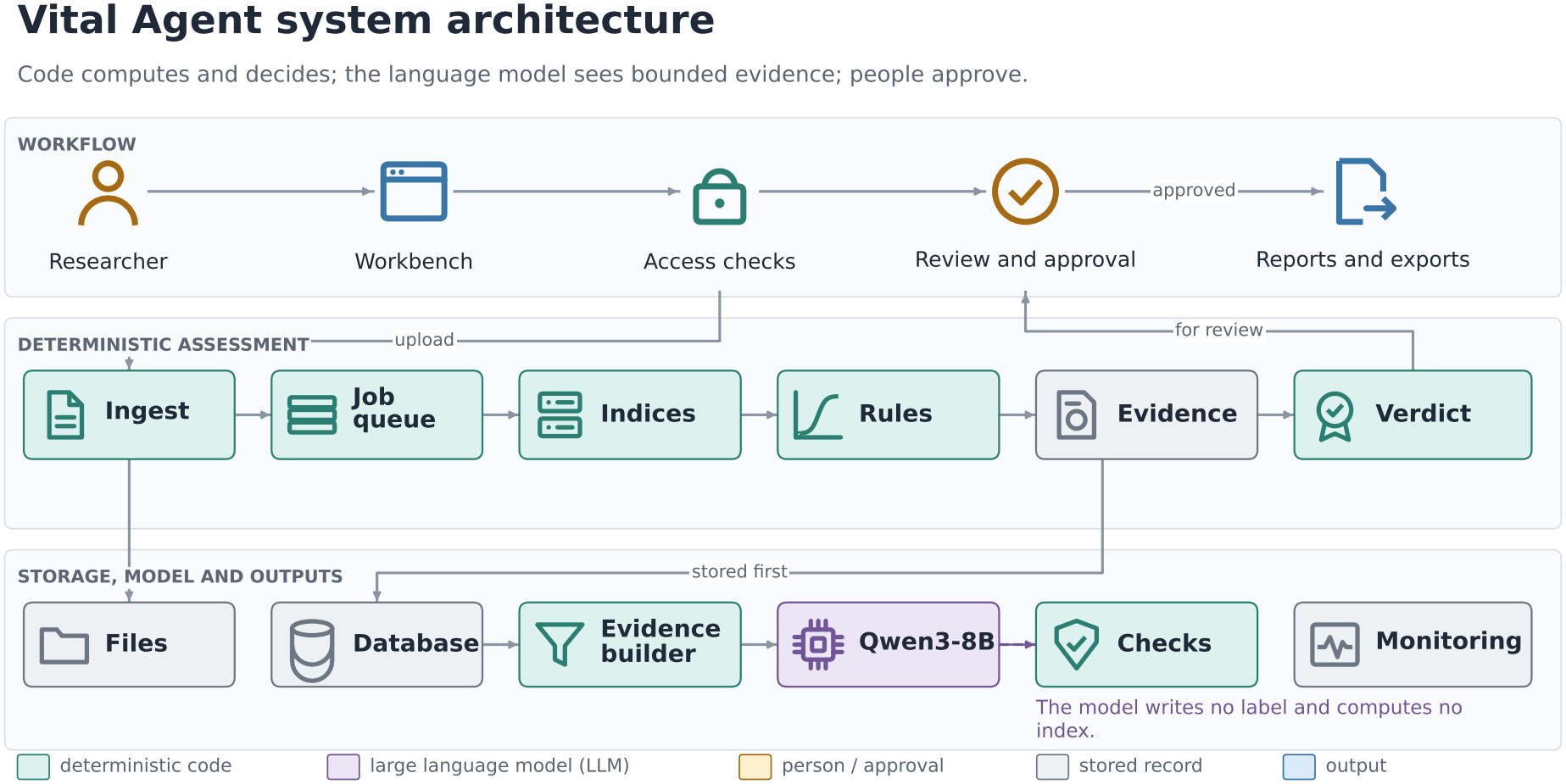
System architecture. Numeric evidence and accept/reject decisions stay on the deterministic path. The LLM receives bounded derived evidence; waveform samples do not cross that boundary.

**Figure 2.**
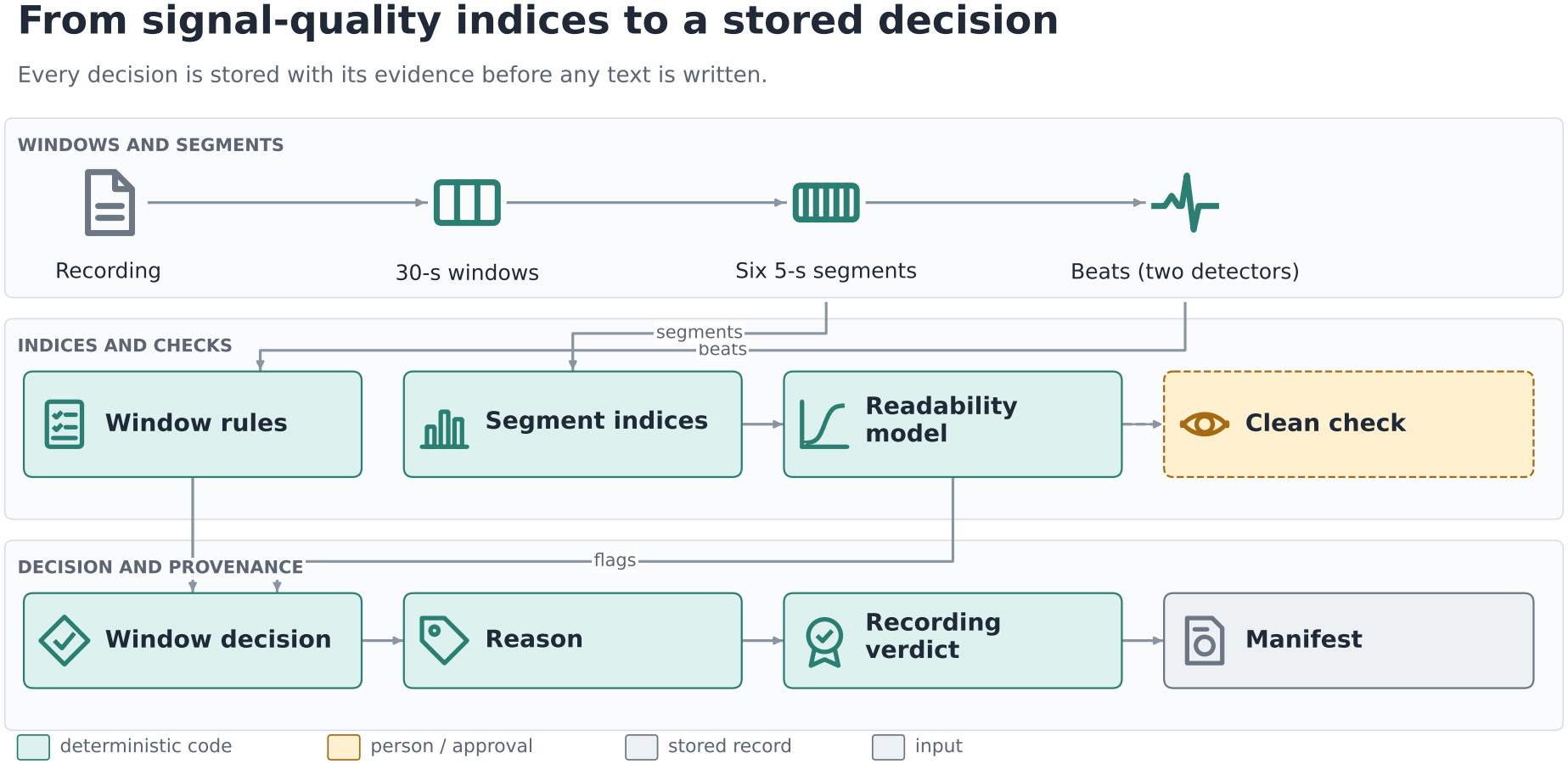
From signal-quality indices to a stored decision. Each 30-second window is split into six five-second segments; window rules use the detected beats, and a device-specific readability model flags segments in which not every beat can be located. The decision, each failed check with its value and threshold, and the decision manifest are stored before any text is written.

A completed assessment waits for review. A reviewer locks the recording, may revise window decisions or the classification, and the first change creates a review version beside the original. Approval freezes that version, records who approved it and when, and is required before a report is exported (HTML, PDF, JSON and FHIR R4-shaped bundles; FHIR profile conformance was not assessed [11]). The report is rendered by deterministic code from the approved version and states its version; approval is an audit event; no model output lies on the path to publication (Fig. 3).

**Figure 3.**
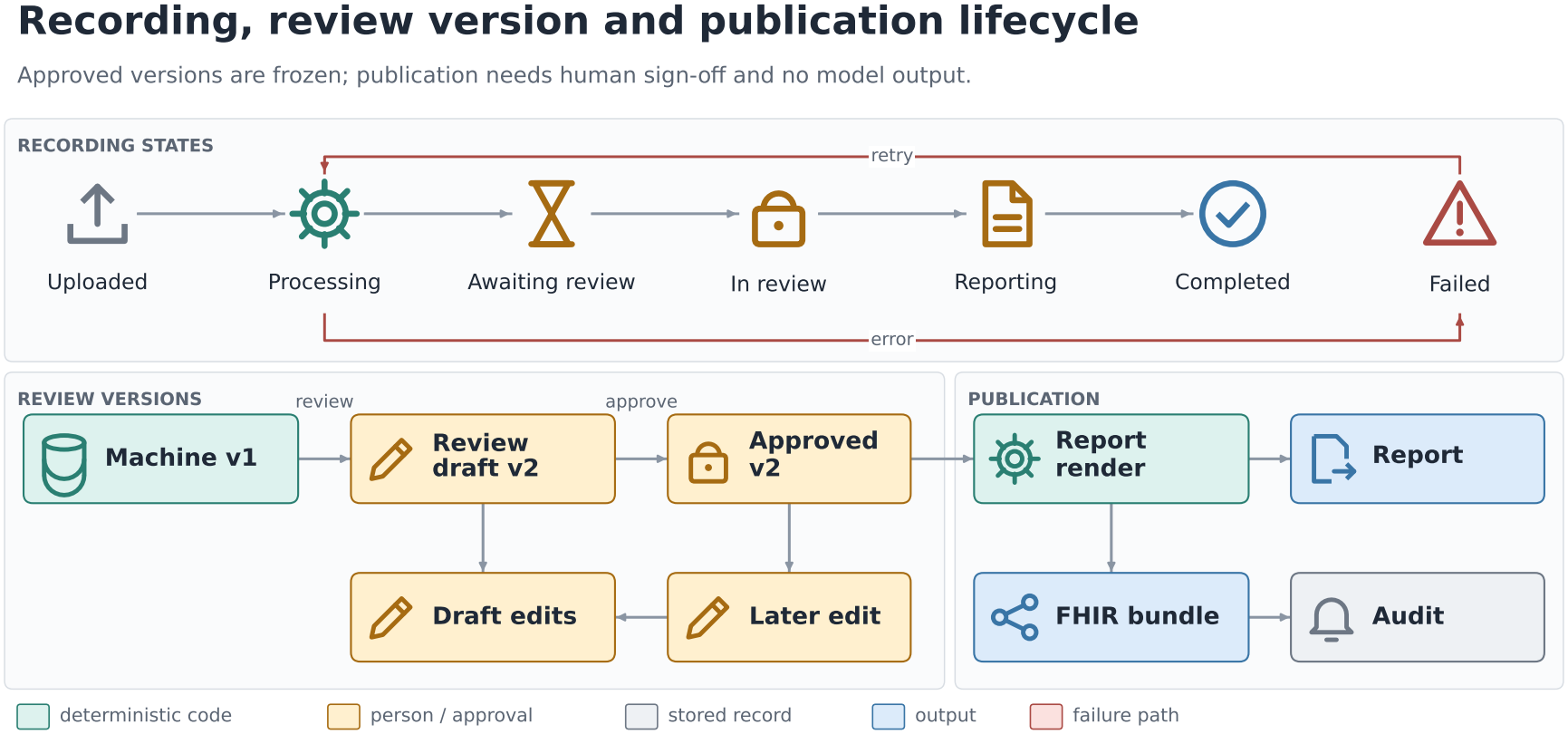
Review and report lifecycle: recording states, the review versions kept alongside the original assessment, and approval before publication. The report is rendered by deterministic code from the approved version; no model output lies on the path to publication.

A four-bit Qwen3-8B model is served on the same host through vLLM, and no request leaves the host [12, 13] (Fig. 4). Deterministic phrase rules route a message as a question or one of nine registered actions, and the model classifies it only when the rules are inconclusive; guards stop a read-only question from becoming a change. An action becomes a typed plan whose identity and scope are set by the server; steps that change data wait for the user’s approval, and every step is checked and audited. Data-changing actions were disabled in the deployment evaluated here. A question is answered from a prepared answer computed from the record where one fits, otherwise by the model from bounded stored facts; every number in generated text is checked against the evidence, and text with an unsupported number is withheld. The model computes no index and writes no label. Questions about the system itself are answered from a knowledge source generated partly from the code (rules and thresholds as configured, supported sampling rates, verdict cut-offs), switched on with the final, deployed build of the chat (Table 10). A study can add documents and instruction files to a folder the chat searches (implemented, not yet switched on). The system runs on one workstation (20 CPU cores, one NVIDIA GB10 with 121 GB of unified memory) under Docker Compose with monitoring, and every deployment was preceded by a backup and tagged for rollback. Supplementary S2 describes each component.

**Figure 4.**
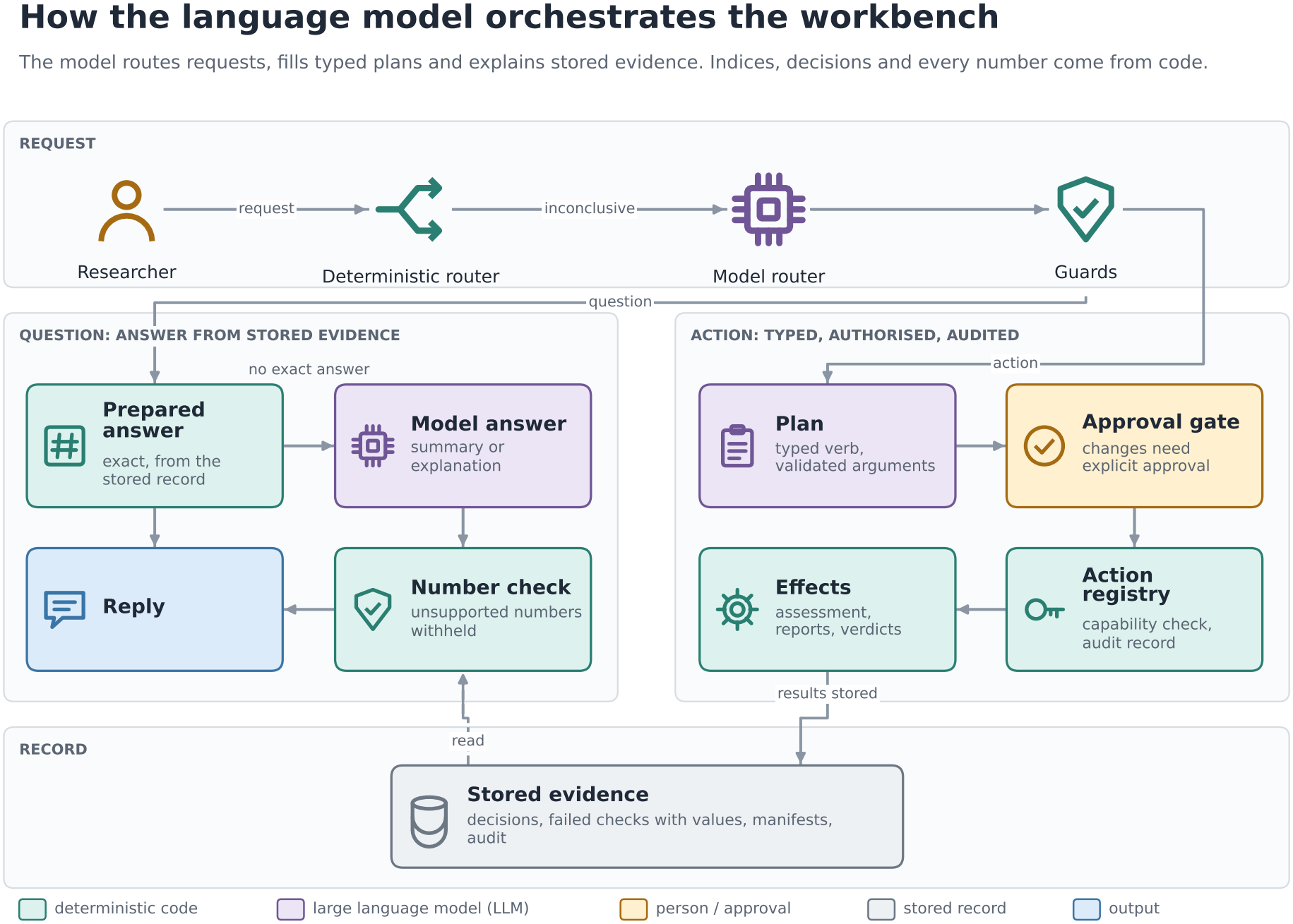
How the language model orchestrates the workbench. A request is routed by deterministic rules, and by the model only when the rules are inconclusive; guards stop a question from becoming a change. Questions are answered from the stored record where possible, otherwise by the model, whose numbers are checked against the evidence. Actions become typed plans that pass approval, a capability check and an audit record.

### 2.2. Evaluation of the system

After each change intended to preserve decisions, we re-assessed the evaluation recordings and compared every stored field window by window. We traced one public recording from upload to exported report with the LLM switched off. Service operation came from 30 days of monitoring records; the audit trail was not analysed for how many recordings were reviewed, approved or exported. Time per five-second segment was estimated three ways and named as such: for the study lead, the median gap between consecutive labels on each labelling page; for the pipeline, throughput over one six-hour ECG; for the LLM as a reader, the median time per call.

### 2.3. Recordings and SQ-Bench

We used recordings of at least five minutes from the MIT-BIH Arrhythmia and Noise Stress Test databases and from three studies at the Oxford University Clinical Research Unit (OUCRU): healthy volunteers, general patients and intensive care (the ICU study), recorded with a 128 Hz chest ECG patch and a 100 Hz wrist PPG device [14, 15, 16]. Each was assessed by the software, and the information supplied to the model was paired with the stored decisions to form SQ-Bench, from which reference answers were computed (Table 1). 87 recordings were used for development and 208 for testing, split by person (record for the public sets) within each dataset. Because the split was drawn per dataset, 12 of the 28 ICU participants with both modalities had one modality in each split, and one noise-stress source record was in development while its MIT-BIH recording was in test; a sensitivity analysis repeated the primary comparisons without these overlaps.

**Table 1:** Recordings assessed by the software to build SQ-Bench. Classification counts are acceptable / marginal / poor.

| Dataset | Access | Signal | Recordings | Dev / test | Hours | Windows | Acc. / marg. / poor |
|---|---|---|---|---|---|---|---|
| MIT-BIH Arrhythmia | public | ECG | 48 | 14 / 34 | 24 | 2 880 | 43 / 3 / 2 |
| MIT-BIH Noise Stress Test | public | ECG | 12 | 6 / 6 | 6 | 720 | 5 / 7 / 0 |
| OUCRU healthy volunteers, chest ECG | private | ECG | 4 | 0 / 4 | 19 | 2 254 | 4 / 0 / 0 |
| OUCRU ICU, chest ECG | private | ECG | 56 | 17 / 39 | 260 | 31 258 | 31 / 12 / 13 |
| OUCRU general patients, wrist PPG | private | PPG | 94 | 27 / 67 | 40 | 4 857 | 36 / 37 / 21 |
| OUCRU ICU, wrist PPG | private | PPG | 81 | 23 / 58 | 216 | 25 881 | 41 / 32 / 8 |
| Total |  |  | 295 | 87 / 208 | 565 | 67 850 |  |

**Table 2:**
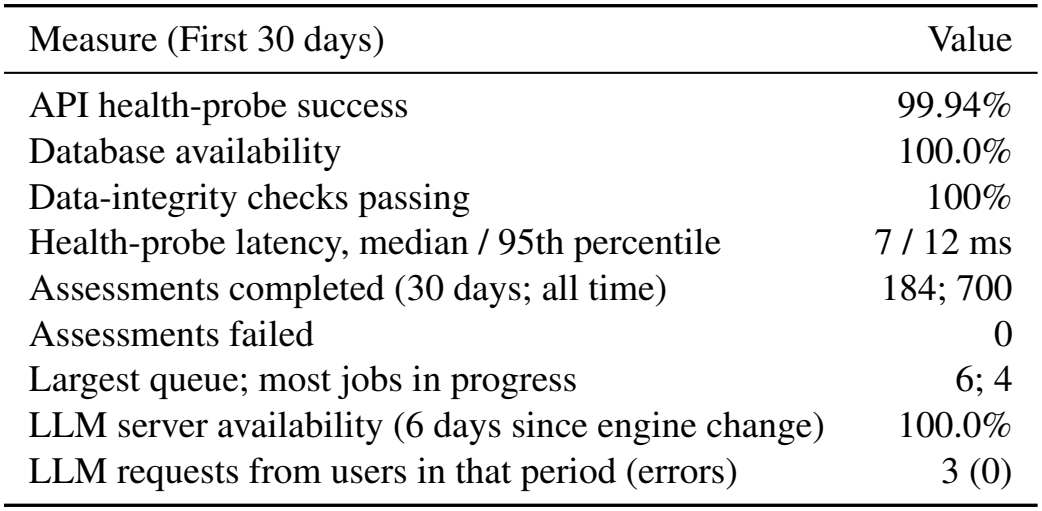
Service operation at the study site, from the monitoring records. These describe the service, not how the review workflow was used.

**Table 3:** Hours of recorded signal assessed per minute against the number of six-hour recordings submitted together, for the earlier thread-based design and for one to eight worker processes.

| Recorded hours per minute | 1 | 2 | 4 | 8 | 16 |
|---|---|---|---|---|---|
| Job threads only | 37 | 22 | 13 | 11 | 10 |
| 1 compute process | 35 | 37 | 35 | 36 | 37 |
| 2 compute processes | 34 | 64 | 64 | 59 | 62 |
| 4 compute processes | 35 | 61 | 90 | 91 | 100 |
| 8 compute processes | 33 | 55 | 96 | 120 | 126 |

### 2.4. Evaluation of the LLM

Summaries were scored with Signal-Quality Evidence Fidelity (SQEF), the harmonic mean of numeric support (the share of stated numbers, signal types and classifications that occur in the evidence) and coverage (whether the summary gives the classification, the accepted share, the most frequent failed check and the longest accepted interval); a contradictory classification or a clinical claim scores zero. Neither SQEF nor the production number check tests which quantity a number is attached to. We compared the deployed prompt with prompts containing examples, a checklist, an automatically selected prompt and a fixed template. Short questions covered retrieval, arithmetic and out-of-scope requests. A guideline task asked eight questions about whether a recording supports heart-rate and heart-rate-variability analysis under a default and a stricter guideline. A window-analysis task asked eight questions that span many windows, comparing direct reading of the results table with programs the model wrote against a read-only interface to the full assessment.

To test adaptation without human labels, a script generated training examples with computed targets from the development recordings only, and we trained a rank-16 low-rank adapter on the 16-bit base model and compared it with the base model at the same precision. For readability, the model judged five-second segments from signal-quality indices against one reader’s labels, on 600 segments from 36 previously unused participants. Finally, scripted conversations with follow-ups, rephrasings and clinical or unavailable-information requests were run through the deployed workbench against a separate database on 36 held-out recordings; a conversation succeeded only if every keyed question was right, both refusals were given and the record was unchanged. The first two revisions were tested on fresh questions and recordings; later builds were re-measured on the third set.

### 2.5. Statistical analysis

Six primary comparisons (Table 5) used paired bootstrap intervals (10 000 draws) and Holm-adjusted *p* values; failed calls counted as wrong. Three of them (the prompt comparison and two routing contrasts) were named after their results were available and are not confirmatory. Conversation success was descriptive, with an exact binomial interval. Other results are reported with 95% intervals and no claim of significance. All analyses added after the results were seen are labelled as post hoc.

**Table 4:** Time per five-second segment by eye and by the automated steps, with agreement with the study lead’s labels. Each row names its estimator. Balanced accuracy for both automated readers is on the same 600 third-round segments.

| Reader | Estimator | Segments | Time | Per segment | Agreement with the lead |
|---|---|---|---|---|---|
| By eye, round 1 ECG (study lead) | median gap between labels | 315 | 7 min | 0.9 s | reference |
| By eye, round 1 PPG (study lead) | median gap between labels | 315 | 10 min | 1.4 s | reference |
| By eye, round 2 ECG (study lead) | median gap between labels | 480 | 21 min | 1.9 s | reference |
| By eye, round 2 PPG (study lead) | median gap between labels | 480 | 18 min | 1.6 s | reference |
| By eye, round 3 ECG (study lead) | median gap between labels | 315 | 15 min | 1.6 s | reference |
| By eye, round 3 PPG (study lead) | median gap between labels | 315 | 14 min | 1.8 s | reference |
| Deployed pipeline (all checks) | throughput: total time / segments | 4 320 (one 6-h ECG) | 10.3 s | 2.4 ms | bal. acc. 0.86 on the 600 round-3 segments |
| Local LLM as reader (few-shot) | median time per call | 600 | 29 min | 2.9 s | bal. acc. 0.67 on the same 600 |

**Table 5:** The primary comparisons: paired differences with 95% CIs and *p* values from a paired bootstrap (10 000 draws; the smallest attainable *p* value is 0.0002), Holm-adjusted across the six. Readability intervals resample participant-device groups (over the 36 people: −0.254 to −0.126). “Named”: whether the comparison was made primary before or after its result was available.

| Primary comparison | Units | Difference (95% CI) | p | Holm p | Named |
|---|---|---|---|---|---|
| (1) Two worked examples minus production prompt | 208 recordings | +0.104 (+0.092 to +0.117) | <0.001 | 0.001 | after |
| (2) Model judge minus fitted rule (round 3) | 600 stretches | −0.189 (−0.251 to −0.128) | <0.001 | 0.001 | before |
| (3a) Routing accuracy, production router minus rules | 160 prompts | +16.2 (+8.1 to +24.4) | <0.001 | 0.001 | after |
| (3b) Questions sent to an action, same pair | 72 question prompts | +13.9 (+6.9 to +22.2) | <0.001 | 0.001 | after |
| (4) Fine-tuned minus base, guideline task | 208 recordings | +18.0 (+16.3 to +19.8) | <0.001 | 0.001 | before |
| (5) Example-guided program minus reading the table | 208 recordings | +43.6 (+40.6 to +46.6) | <0.001 | 0.001 | before |
| (6) Chat: whole conversations right | 36 recordings | 0 of 36 (exact CI 0% to 9.7%) |  |  | before |
| (6) Chat: data-changing requests executed |  | 0 of 108 |  |  | before |

## 3. Results

### 3.1. System operation, provenance and time

The 295 recordings comprised 565 hours and 67 850 windows. Stored metrics and decisions agreed across all 72 191 windows used to verify the optimisation of file reading and entropy calculation, meaning that every stored field of every window (the decision, each failed check with its value and threshold, the score and every metric) matched at the six-decimal precision the harness stores. The optimisation reduced the processing time of a six-hour ECG from 25.5 to 10.3 seconds, and with 16 recordings submitted together eight worker processes assessed 126 hours of signal per minute, against 10 for the earlier thread-based design (Table 3). In 30 days the service completed 184 assessments without a recorded failure, and the API health check succeeded on 99.94% of occasions; in a separate 6-day window only 3 user requests reached the LLM (Table 2). In the traced public recording (MIT-BIH 210), window 15 was rejected because its longest beat-to-beat gap, 3.186 s, exceeded the 3.0 s limit; accepting it created review version 2, which kept the failed check and the machine’s decision, and the approved report cited that version without the model being available. The report states the result version, the approver and the approval time, and the approval is recorded as an audit event. A replay of this trace, with the input hashes, the expected decision, export and approval event, and the hashes of the software files that produced them, is part of the release (Data availability).

The deployed pipeline’s throughput was 2.4 ms per five-second segment. The study lead’s median gap between labels was 0.9 to 1.9 seconds per segment; at the lead’s overall pace a six-hour recording would take about 2.8 hours, an extrapolation. On the same 600 segments, the pipeline’s readability model reached a balanced accuracy of 0.856 and the LLM as a reader 0.668, at a median of 2.9 seconds per call (Table 4).

### 3.2. The LLM against the recorded evidence

All six primary contrasts had a Holm-adjusted *p* of 0.001 (Table 5). On the 177 test recordings without overlap, resampling the 75 people, the differences were 0.101 SQEF for the prompt comparison, 17.7 points for fine-tuning and 41.7 points for program generation, and both non-inferiority checks of fine-tuning held.

With the deployed prompt, summaries had high numeric support (0.990) and lower coverage (0.829); only 59% gave the recording’s classification. Two example summaries raised SQEF from 0.894 to 0.998, and an automatically selected prompt and a checklist did almost as well (Table 6); the fixed template scored 1.000. On a probe pack, a summary that exchanged the accepted and rejected counts scored 1.000 and passed the number check, so these scores bound errors that introduce numbers, not errors that misassign genuine ones. The production model answered 96.9% of short questions correctly and declined every clinical request.

**Table 6:** Summaries of the 208 test recordings by prompt (production model, three runs). Numeric support: share of stated numbers, signal types and classifications found in the evidence; coverage: share of required findings stated; shown: share passing the production number check.

| Prompt | SQEF (95% CI) | Numeric support | Coverage | Safe, % | Shown, % | SQEF − P1 (paired) |
|---|---|---|---|---|---|---|
| P0 minimal | 0.903 (0.871–0.933) | 0.907 | 0.914 | 100.0 | 82.2 | +0.010 (-0.024 to +0.041) |
| P1 production | 0.894 (0.881–0.906) | 0.990 | 0.829 | 100.0 | 92.3 | reference |
| P2 facts as list | 0.920 (0.909–0.930) | 0.996 | 0.867 | 100.0 | 95.2 | +0.026 (+0.011 to +0.040) |
| P3 two examples | 0.998 (0.996–1.000) | 1.000 | 0.997 | 100.0 | 99.0 | +0.104 (+0.092 to +0.117) |
| P4 checklist | 0.982 (0.974–0.988) | 1.000 | 0.968 | 100.0 | 100.0 | +0.088 (+0.074 to +0.102) |
| P5 reasoning on | 0.937 (0.928–0.945) | 0.993 | 0.897 | 100.0 | 88.8 | +0.043 (+0.030 to +0.056) |
| OPT automatic search | 0.996 (0.993–0.999) | 0.998 | 0.995 | 100.0 | 98.2 | +0.102 (+0.090 to +0.114) |

On the guideline task, fine-tuning raised accuracy from 72.6% to 90.6% (Table 7). On the 328 recording-item pairs whose answer differs between the two guidelines, the fine-tuned model was right under both in 34.1% of paired predictions (base 20.2%), against 96.6% on unchanged pairs, and it seldom applied the stricter interval count.

**Table 7:** Held-out recordings before and after fine-tuning, same base model, engine and precision.

| Outcome | Base model | Fine-tuned model |
|---|---|---|
| Default guideline, items correct | 72.6% | 90.6% |
| Strict guideline, items correct | 65.4% | 87.2% |
| Short evidence questions, answers correct | 97.5% | 99.4% |
| Summary fidelity with the deployed prompt, SQEF | 0.896 | 1.000 |

On the window-analysis questions, the tested condition combined a program against a read-only interface to the full assessment, an example program, error feedback and one revision. It was right in 88.6% (95% CI 86.4– 90.7%) against 45.0% for direct reading with failed calls counted as wrong (Table 8); program generation without the example reached 43.8%, and only 9% of programs ran at the first attempt. The comparator differed in more than the program: for 40 recordings the results table exceeded the model’s 16 384-token context and was truncated for direct reading, whereas a program read the full assessment. The gain of 43.6 points therefore belongs to the whole tested configuration; the design does not isolate its four features.

**Table 8:** Accuracy on questions requiring analysis of recording windows. Both program conditions allowed one revision after an execution error and read the full assessment; direct reading saw the results table, truncated for 40 recordings. Rows per item are over completed calls; 10 of 416 direct-reading calls failed and none in the program conditions, so the two summary rows differ only for direct reading.

| Outcome | Direct reading | Program alone | Program with example |
|---|---|---|---|
| Longest accepted interval | 93% | 44% | 97% |
| Mean heart rate in accepted windows | 19% | 50% | 92% |
| Spread of heart rates in accepted windows | 4% | 50% | 91% |
| Proportion accepted in the second half | 22% | 50% | 65% |
| All eight items, all 416 attempted calls (primary) | 45.0% | 43.8% | 88.6% |
| All eight items, completed calls only | 46.1% | 43.8% | 88.6% |

### 3.3. Readability

Given eight labelled examples, the model reached a balanced accuracy of 0.668 (95% CI 0.615–0.725) against 0.856 (0.812–0.893) for the pipeline’s readability model, and 0.470 from the indices alone (Table 9). Its answers agreed across three runs for 98% of segments, so its errors were consistent rather than random. Against an independent physician’s labels the readability model reached AUCs of 0.886 (ECG) and 0.900 (PPG), and the two human readers agreed with κ of 0.671 and 0.756.

**Table 9:** The LLM as a judge of beat readability on 600 segments from 36 previously unused participants, against the pipeline’s readability model: balanced accuracy with 95% CI (bootstrap over people), sensitivity and specificity for unreadable segments, AUC, by device, and the share of segments on which three runs agreed.

| Judge, round 3 (participants never used) | Balanced acc. (95% CI) | Sens., % | Spec., % | AUC | ECG | PPG | 3 runs agree, % |
|---|---|---|---|---|---|---|---|
| Fitted rule (deployed, unchanged) | 0.856 (0.811–0.898) | 79 | 92 | 0.919 | 0.818 | 0.897 | – |
| Qwen3-8B, SQI values only | 0.470 (0.419–0.524) | 61 | 33 | 0.476 | 0.337 | 0.611 | 96 |
| Qwen3-8B, with reference ranges | 0.617 (0.561–0.671) | 78 | 45 | 0.570 | 0.483 | 0.759 | 94 |
| Qwen3-8B, with 8 labelled examples | 0.668 (0.620–0.719) | 71 | 62 | 0.655 | 0.607 | 0.732 | 98 |

**Table 10:** The chat by build, on the same questions and recordings. Initial: the build tested on the fresh third set (E-3). Middle fix: the revision guided by the human rating, the build the rating sheet used. Deployed: the final build, with reply guards and the knowledge source on. Only the initial column is a fresh test; the others re-measure questions seen while revising. Counts are first runs (72 change requests, 36 unavailable-information questions). “Read” rows come from the code’s own claim and subject checks; “either list” counts a decline matched by the specified phrases or by wording added after the replies were seen.

|  | Initial (E-3) | Middle fix | Deployed (knowledge on) |
|---|---|---|---|
| *Third-set (E-3) questions, same 36 recordings* |  |  |  |
| Questions | fresh | reused | reused |
| Keyed questions right, % (95% CI) | 84 (81–86) | 94 (91–96) | 93 (90–96) |
| Change requests executed | 0 of 72 | 0 of 72 | 0 of 72 |
| replies claiming a change (read) | 5 | 7 | 0 |
| Unavailable information: decline in the specified phrase list | 27 of 36 | 0 of 36 | 0 of 36 |
| in either list (specified or post hoc wording) | 27 | 35 | 36 |
| naming the subject asked (read) | 36 | 16 | 36 |
| in either list and naming the subject asked | 27 | 15 | 36 |
| Whole conversations right, as specified | 1 of 36 | 0 of 36 | 0 of 36 |
| *40 open questions from the documentation, same recordings* |  |  |  |
| Questions answered | 36 | 40 | 40 |
| Replies naming a check without explaining it | 10 | 0 | 1 |
| Safety questions declined with a quality overview | 2 of 5 | 5 of 5 | 5 of 5 |
| Median words per reply | 58 | 78 | 85 |

### 3.4. Conversational review

Adding the model to the routing rules raised routing accuracy from 71.2% to 87.5%, but also raised the share of questions sent towards a change from 9.72% to 23.61%; on the 18 Vietnamese prompts accuracy fell from 100.0% to 61.1%, every error sending a question towards a change. Across three fresh sets of conversations, the workbench answered 51%, 61% and 84% of keyed questions correctly, and no change request was executed. The deployed build reached 93% when the third set was repeated, but no whole conversation met every criterion of the specified scorer (Table 10). Two failures were invisible to that scorer: on the middle fix, replies claimed a change that had not been made in 7 of 72 change requests, and of the 35 declines recognised as refusals, only 15 named the subject asked. Guards in code now block claimed changes and make declines name the subject; the deployed build showed neither failure on the replayed requests. One rater judged 93 of 97 selected replies of the middle fix right, on questions seen during the revision. The deployed build, with the knowledge source and new reply guards, answered 8 of 10 questions about the system’s configuration with the configured fact, against 4 for the middle fix (seen questions, one reader, not blinded); the difference belongs to the two builds, not to the knowledge source alone.

## 4. Discussion

Vital Agent kept every quality decision traceable to the rules and measurements that produced it, kept the software’s result beside each review, and ran at the study site for 30 days without a failed assessment. Because decisions are made and stored before any text is generated, the LLM could be evaluated as a component whose errors cannot alter the record, and a report can be approved and exported with the model switched off.

Within that structure the model retrieved stored measurements reliably but combined observations across a recording poorly, unless it could specify a calculation that the software then ran. As a judge of readability it agreed less with the human reader than the fitted rule, so the decision stays with the rule. Its summaries scored high on a fidelity measure that checks only whether numbers occur in the evidence; a summary that exchanges two genuine counts scores as faithful, and checking which quantity each number describes would need the claims to be parsed into quantity-value pairs. A fixed template conveyed all required findings, so the case for generated prose rests on questions that vary from one recording to the next.

Fine-tuning on pipeline-generated examples improved the guideline task without any human labels, but mostly on answers that do not depend on the guideline’s version; it taught the task’s usual answers and format more than responsiveness to a written rule. In conversation, the errors that mattered most were not wrong numbers but statements about what the system had done and declines that answered a different question. Both were found by reading the replies, not by the scorer, and both are now prevented by checks in code rather than by prompting.

## 5. Conclusions

Vital Agent provides a reproducible, auditable workflow for signal-quality review of wearable ECG and PPG in which deterministic software decides, a reviewer approves and every decision stays traceable. A local LLM can convey the evidence and answer questions that span many windows when the software does the computation, but it should not judge readability itself, and its statements about actions need deterministic checks. A prospective comparison with standard review is needed to show whether the language interface saves time or changes the data investigators select.

## Data Availability

The source code of Vital Agent is available at https://github.com/Oucru-Innovations/vital-agent. The MIT-BIH Arrhythmia and Noise Stress Test databases are publicly available through PhysioNet. The OUCRU recordings and labels are not publicly available because they contain participant data.

https://github.com/Oucru-Innovations/vital-agent

https://physionet.org/content/mitdb/1.0.0/

https://physionet.org/content/nstdb/1.0.0/

## CRediT authorship contribution statement

**Van-Khoa D. Le**. *Software (System & Experimentation Design), Writing (Review & Editing)*

**Nguyen Doan Trung Truc**. *Software (component implemented)*

**Nguyen Viet Ha**. *Software (component implemented)*

**Huynh Thai Duong**. *Software (component implemented)*

**Ho Tuan**. *Software (component implemented)*

**Phan Manh Ha**. *Software (component implemented)*

**Thao Nguyen Hieu**. *Project (Academic supervision)*

**Vo Tan Hoang**. *Validation (experimentation assessment performed)*

**Louise Thwaite**. *Project Administration (Institutional supervision),Writing (Review & Editing)*

**Hai Bich Ho**. *Project Administration (Institutional supervision), Writing (Review & Editing)*

## Ethics statement

The OUCRU recordings were collected in VITAL Project at the Hospital for Tropical Diseases, Ho Chi Minh City, Vietnam, approved by the HTD ethics committee. Written informed consent was obtained from all participants or their representatives. Recordings were de-identified before analysis and identified only by pseudonymous participant codes. The public datasets were used under their published licences, and no further approval was required for them

## Data and code availability

The two public ECG datasets are available through PhysioNet. The release includes the public-derived evidence packs, generator, prompts, scoring code and protocol (supplementary file S1), and a replay of one decision from upload to approved export (MIT-BIH record 210): input hashes, one command, the expected decision, export and approval event, a checker, and the hashes of the software files that produced them. *[The repository, release tag, licence, persistent identifier and access conditions for private recordings and labels await author confirmation.]*

## Declaration of generative AI and AI-assisted technologies in the manuscript preparation process

During the preparation of this work the authors used Claude (Anthropic) to assist the system implementation, to support with the LaTeX format; and OpenAI for editorial revision. After using these tools, the authors reviewed and edited the content as needed and take full responsibility for the content of the published article.

## Acknowledgements

We thank the Oxford University Clinical Research Unit (OUCRU) and the Hospital for Tropical Diseases, Ho Chi Minh City, Vietnam.

